# Shared genetic liability links internalising and gynaecological conditions in females

**DOI:** 10.64898/2026.12.22.26371198

**Authors:** Poppy Z Grimes, Jodi T Thomas, Brittany L Mitchell, Eske M Derks, Jackson G Thorp

## Abstract

Depression, anxiety and PTSD frequently co-occur with gynaecological conditions in females, but the genetic architecture underlying this shared risk remains poorly understood. Applying genomic structural equation modelling to female-specific GWAS of three internalising and eight gynaecological conditions, we identified correlated latent factors (*r_g_* = 0.48, SE = 0.03). Eleven candidate traits jointly mediated 62-72% of this association depending on direction, with chronic pain and irritable bowel syndrome (IBS) alone accounting for 57-69%, while a residual direct association remained. Multivariate GWAS of the shared liability identified 91 loci and 94 high-confidence genes. Gene enrichment was expressed in brain, pituitary and reproductive tissues. Genomic network analysis revealed chronic pain and IBS as the only direct links to shared liability, with chronic pain bridging the remaining traits. Existing compounds target implicated genes, notably *DRD2* and *CACNA2D2*, nominating drug repurposing candidates. These findings reframe internalising–gynaecological comorbidity as partly reflecting shared genetic vulnerability, implicate pain and gut–brain pathways, and highlight potential therapeutic targets.

---

Females experience a higher prevalence of several psychiatric disorders, particularly internalising conditions such as depression and anxiety (2:1, females:males)^1–3^. Though explanations for this preponderance span biopsychosocial domains^4^, higher female heritability for these conditions^5–7^ points to sex-differentiated genetic architecture that warrants female-specific investigation.

One candidate source of this sex-differentiated risk is reproductive biology. Females with gynaecological conditions show elevated rates of internalising disorders; for example, depression and anxiety are more prevalent among those with polycystic ovary syndrome (PCOS) or pelvic pain^8^. This comorbidity could arise because one condition causes the other, or because shared genetic risk factors influence both. Consistent with the latter, genetic overlap exists between several internalising and gynaecological conditions (*r_g_* = 0.2-0.5)^9,10^. Beyond direct fluctuations in sex hormones that influence mood and stress-response systems^11^, internalising–gynaecological comorbidity frequently involves broader systemic disturbances across chronic pain and central sensitisation^12–15^, immune-inflammatory signalling^14,16^, gastrointestinal dysfunction^17,18^, sleep and fatigue^19^, and endocrine-metabolic regulation^20,21^. However, genetic overlap alone does not reveal which biological pathways carry that shared risk. It remains unclear whether these co-occurring traits mediate shared liability or act through independent mechanisms.

Prior genetic studies of psychiatric–gynaecological overlap have largely examined pairwise associations, such as between endometriosis and depression, in sex-combined samples^22^ or smaller female-only cohorts^23^ (*n_cases_*= 8,276). Recent work has modelled the shared genetic architecture within psychiatric^24^ and within gynaecological domains^25^, and one study estimated the genetic correlation between depression and a gynaecological factor^9^. However, to the best of our knowledge no study has jointly modelled multiple internalising and gynaecological conditions in a single framework, nor performed a multivariate GWAS of their shared liability. Well-powered female-specific GWAS now make this possible. Isolating the liability shared across domains can help separate shared genetic risk from disorder-specific effects. It also remains unknown whether traits that frequently co-occur with both domains, such as pain or inflammation, mediate this shared risk, which would indicate which biological pathways drive their co-occurrence.

Here, we characterise the shared genetic architecture of internalising and gynaecological conditions in females, evaluate how systemic traits relate to this shared liability, and examine the underlying genes, biological pathways, and potential drug targets. First, we use genomic structural equation modelling^26^ to derive latent internalising and gynaecological factors across eleven conditions using female-specific GWAS data. Second, we test pain, inflammatory, gastrointestinal, sleep, and metabolic traits as candidate mediators of the genetic association between these internalising and gynaecological factors, modelling in both directions. Third, we conduct a multivariate GWAS of the shared gynaecological–internalising liability and combine functional annotation with transcriptome-wide structural equation modelling to pinpoint associated genes, tissue-specific expression patterns, and drug repurposing targets. Lastly, we use genomic network analysis^27^ to distinguish which of the mediating traits are directly linked to shared internalising–gynaecological liability and which are linked only through other traits.

## Results

### Moderate genetic overlap between internalising and gynaecological latent factors in females

We specified genomic structural equation models using female-specific GWAS summary statistics for three internalising conditions (major depressive disorder [MDD], anxiety disorder [ANX], post-traumatic stress disorder [PTSD]) and nine gynaecological conditions (endometriosis, dysmenorrhea [painful periods], infertility, menorrhagia [heavy periods], pelvic inflammatory disease [PID], ovarian cysts, uterine fibroids [UTF], genital polyps, and polycystic-ovary syndrome [PCOS; now PMOS^28^]) (**Supplementary Table 1**).

All twelve traits were significantly and positively genetically correlated with one another (**Figure 1A**), supporting a formal latent factor model. MDD, ANX and PTSD formed a tightly correlated internalising cluster (*r_g_* = 0.83–0.95, *p_FDR_* < 1x10^-4^), as did a gynaecological subset comprising dysmenorrhea, ovarian cysts, PID and menorrhagia (*r_g_* = 0.80-0.94, *p_FDR_* < 1x10^-4^). Across domains, correlations ranged from *r_g_* = 0.11 (PCOS–MDD; *p_FDR_* = 2.45x10^-4^) to *r_g_* = 0.63 (PID– PTSD; *p_FDR_*= 4.16x10^-43^). Internalising conditions correlated most strongly with PID (*r_g_* = 0.49– 0.63) and dysmenorrhea (*r_g_* = 0.56–0.59), and most weakly with UTF (*r_g_* = 0.14–0.20) and PCOS (*r_g_* = 0.11–0.13). Consistent with its weak–moderate correlations with other gynaecological traits (*r_g_* = 0.04–0.31), PCOS did not load onto the gynaecological factor in an exploratory factor analysis (loading = 0.23, below the 0.4 threshold) and was excluded from further analyses.

**Figure 1.**
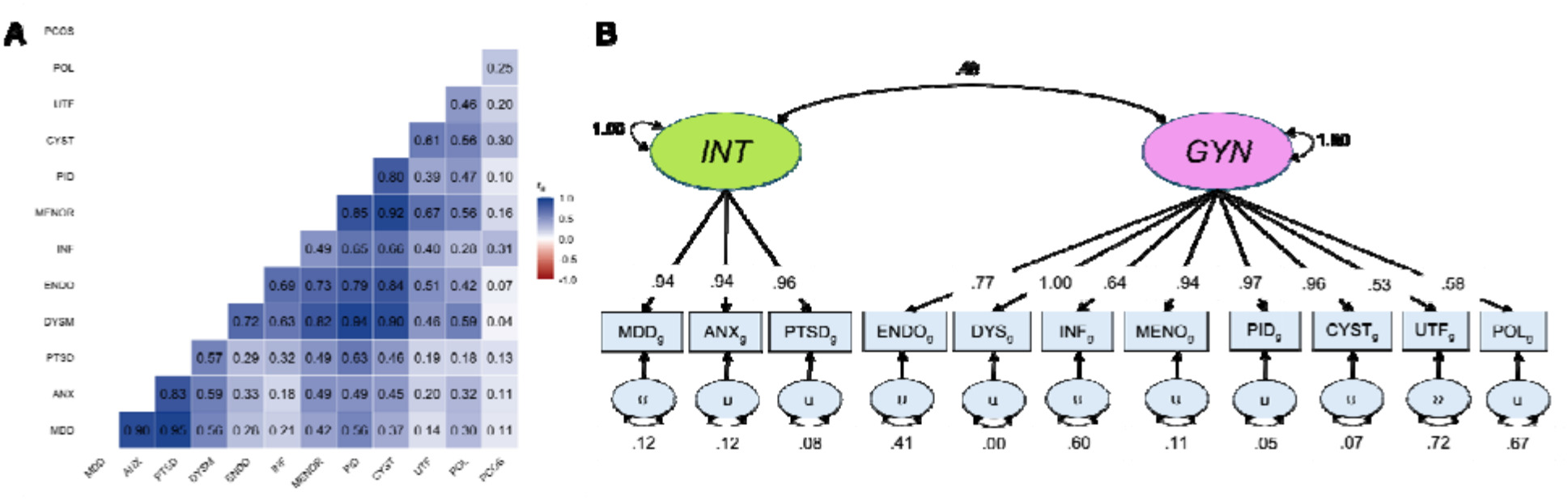
Shared genetic architecture between female psychiatric and gynaecological conditions. **A)** Heat map of global genetic correlations between trait pairs estimated with LDSC and **B)** Multivariate genomic structural equation model of the shared covariance between a latent factor of internalising (*INT*) and gynaecological conditions (*GYN*). Straight arrows represent factor loadings; curved arrows represent residual covariances. MDD = major depressive disorder; ANX = anxiety; PTSD = post-traumatic stress disorder; ENDO = endometriosis, DYS = dysmenorrhea, INF = infertility, MENOR = menorrhagia, PID = pelvic inflammatory disease, CYST = ovarian cysts, UTF = uterine fibroids, POL = genital polyps; PCOS = polycystic ovary syndrome.

The remaining 11 traits were specified in a correlated two-factor model comprising an internalising factor and a gynaecological factor. This model indicated good fit (CFI = 0.97, SRMR = 0.077; **Figure 1B; Supplementary Table 2A**) and a moderate genetic correlation between factors (*r_g_* = 0.48, SE = 0.03, *p* = 1.93x10^-72^).

Dysmenorrhea was fully captured by the gynaecological factor (standardised loading = 1.0; residual variance ≅ 0), so we fitted a leave-dysmenorrhea-out model to assess its dependence on this indicator. The factor structure was robust; model fit was identical to two decimal places (CFI = 0.97; SRMR = 0.08), internalising–gynaecological genetic correlation was similar (*r_g_* = 0.45, SE = 0.03), and standardised loadings of the remaining indicators were stable (original model: 0.53–0.97; reduced model: 0.55–0.99; **Supplementary Table 2B**). This suggests that the genetic variance associated with dysmenorrhea is shared across the remaining gynaecological conditions.

Pain, gastrointestinal, sleep and metabolic traits as candidate mediators of internalising–gynaecological genetic overlap

We next used GenomicSEM mediation models to test whether 14 *a priori* candidate mediators (**Methods**) account for the genetic covariance between gynaecological and internalising liabilities (**Extended Data Figure 1; Supplementary Table 3**). Because genetic correlations are non-directional, models were fitted in both directions, the primary direction: gynaecological (*GYN*) → mediator → internalising (*INT*), and the reverse.

Individually, 11 candidates showed significant indirect effects in the *GYN* → *INT* direction (*p_FDR_* < 0.05; **Table 1; Supplementary Table 4A**). The strongest were chronic pain (β_indirect_ = 0.37, SE = 0.03, *p_FDR_* = 9.80x10^−33^), irritable bowel syndrome (IBS; β_indirect_= 0.27, SE = 0.03, *p_FDR_* = 6.30x10^-17^), and insomnia (β_indirect_ = 0.15, SE = 0.02, *p_FDR_*= 4.44x10^-16^), mediating 56.7%, 43.6%, and 25.4% of the association, respectively. Type 2 diabetes, body mass index, metabolic syndrome, C-reactive protein levels, migraine, hypothyroidism, sleep duration and inflammatory bowel disease showed smaller but significant indirect effects (β_indirect_ = 0.01–0.04, *p_FDR_* < 0.05). The reverse direction, *INT* → *GYN* gave a near-identical ranking (chronic pain 45.3%, IBS 29.7%) but smaller proportions, particularly for insomnia (10.1%), indicating that these mediators share more genetic liability with internalising than with gynaecological conditions. Significance differed between the two directions only for mediators with very small effects (IBD, sleep duration, vitamin D levels; <1.2% mediated).

**Table 1.** GenomicSEM single-mediation models of the genetic association between gynaecological (*GYN*) and internalising (*INT*) factors, fitted in both directions. Each candidate trait was tested in a separate model in which the predictor factor influences the mediator (a path), the mediator influences the outcome factor (b path), and the predictor directly influences the outcome (c’). Models were fitted with *GYN* as predictor and *INT* as outcome, and in the reverse direction. The indirect effect is a*b, with standard errors (SE) estimated by the delta method. Models were estimated by diagonally weighted least squares on the standardised genetic covariance matrix. The outcome factor’s scale differs between directions, so β values should be compared only within a direction; proportions mediated are comparable across directions. P values are Benjamini–Hochberg false discovery rate (*FDR*)-corrected across the 14 candidate traits within each direction. Proportion mediated (%) = indirect effect / total effect (c′ + a × b) × 100. Negative values indicate an indirect effect opposite in sign to the total effect. Path a, b and c′ estimates are given in Supplementary Table 3A.

|  | ***GYN → INT*** |  |  | ***INT → GYN*** |  |  |
| **Candidate mediator** | **Indirect β (SE)** | **Indirect *p<sub>FDR</sub>*** | **% mediated** | **Indirect β (SE)** | **Indirect *p<sub>FDR</sub>*** | **% mediated** |
|---|---|---|---|---|---|---|
| Chronic pain | 0.37 (0.03) | 9.80E-33 | 56.7% | 0.26 (0.03) | 3.42E-14 | 45.3% |
| Irritable bowel syndrome | 0.27 (0.03) | 6.30E-17 | 43.6% | 0.17 (0.04) | 2.20E-04 | 29.7% |
| Insomnia | 0.15 (0.02) | 4.44E-16 | 25.4% | 0.06 (0.02) | 0.02 | 10.1% |
| Type 2 diabetes | 0.04 (0.01) | 3.63E-11 | 6.4% | 0.04 (0.01) | 5.69E-07 | 6.4% |
| Body mass index | 0.03 (0.00) | 2.54E-08 | 4.5% | 0.01 (0.02) | 1.22E-04 | 4.4% |
| Metabolic syndrome | 0.05 (0.01) | 3.42E-08 | 9.8% | 0.07 (0.01) | 2.15E-12 | 11.8% |
| C-reactive protein levels | 0.03 (0.01) | 3.42E-08 | 5.6% | 0.03 (0.01) | 4.02E-04 | 5.4% |
| Hypothyroidism | 0.02 (0.00) | 3.42E-08 | 3.7% | 0.02 (0.01) | 0.02 | 2.9% |
| Migraine | 0.05 (0.01) | 1.91E-06 | 8.5% | 0.03 (0.01) | 0.00 | 6.2% |
| Sleep duration | 0.01 (0.00) | 0.01 | 1.7% | 0.00 (0.00) | 0.45 | 0.7% |
| Inflammatory bowel disease | 0.01 (0.00) | 0.01 | 1.7% | 0.01 (0.00) | 0.19 | 1.3% |
| Vitamin D levels | -0.01 (0.01) | 0.12 | -1.5% | -0.01 (0.00) | 0.02 | -2.0% |
| Blood cortisol levels | 0.01 (0.02) | 0.49 | 2.3% | -0.00 (0.02) | 0.94 | -0.3% |
| Interleukin-6 levels | 0.00 (0.01) | 0.53 | 0.7% | 0.00 (0.01) | 0.94 | 0.2% |

Because single-mediator proportions overlapped (summing to >100%), we fitted the 11 significant mediators jointly. Together they mediated 72.1% (∑β_indirect_= 0.51, SE = 0.04, *p* = 2.43x10^-42^) of the *GYN → INT* association, and 61.6% in the *INT → GYN* direction (∑β_indirect_ = 0.37, SE = 0.04, *p* = 1.78x10^-17^) (**Supplementary Table 4B**). Residual direct effects were significant in both directions (c’ = 0.20, *p* = 1.28x10^-4^; c’ = 0.23, *p* = 1.11x10^-4^), indicating shared liability not captured by these mediators. Model fit was identical across directions (CFI = 0.963; SRMR = 0.060), as expected for statistically equivalent models.

Incremental and leave-one-out models showed that mediation was concentrated in chronic pain and IBS. Adding IBS to chronic pain raised the proportion mediated of *GYN → INT* from 56.7% to 68.8% (*INT → GYN*: 45.3% to 57.0%), and the remaining nine mediators together added only 3.3 and 4.6 percentage points, respectively (**Extended Data Figure 2**; **Supplementary Table 4B-C**). Chronic pain and IBS made comparable unique contributions (13.04 and 12.87 percentage points; reverse: 14.45 and 11.39), whereas no other mediator contributed more than 1.82 percentage points. Unique contributions summed to 29.6 points (28.8 in reverse), indicating that most of the mediated association was shared among mediators, particularly chronic pain and IBS. These analyses partition statistical covariance and do not establish causal or temporally ordered mediation.

### Multivariate GWAS of internalising-gynaecological liability

We modelled the shared covariance between the internalising and gynaecological factors via a hierarchical latent factor (*H*; **Figure 2B**). Multivariate GWAS of *H* identified 240 independent genome-wide significant SNPs across 91 genomic loci (**Figure 2A**; **Supplementary Table 5**), with an estimated effective sample size (Neff) of 699,802. Heterogeneity analysis indicated that effects for 81 of these loci (189 of 240 SNPs) were consistent with the shared *H* pathway (Q_SNP_ *p* ≥ 5x10^-8^, indicating predominantly shared aetiology. The remaining 10 loci (51 SNPs) showed significant heterogeneity (Q_SNP_ *p* < 5x10^-8^), indicating factor or trait-specific effects (**Supplementary Table 6**).

**Figure 2.**
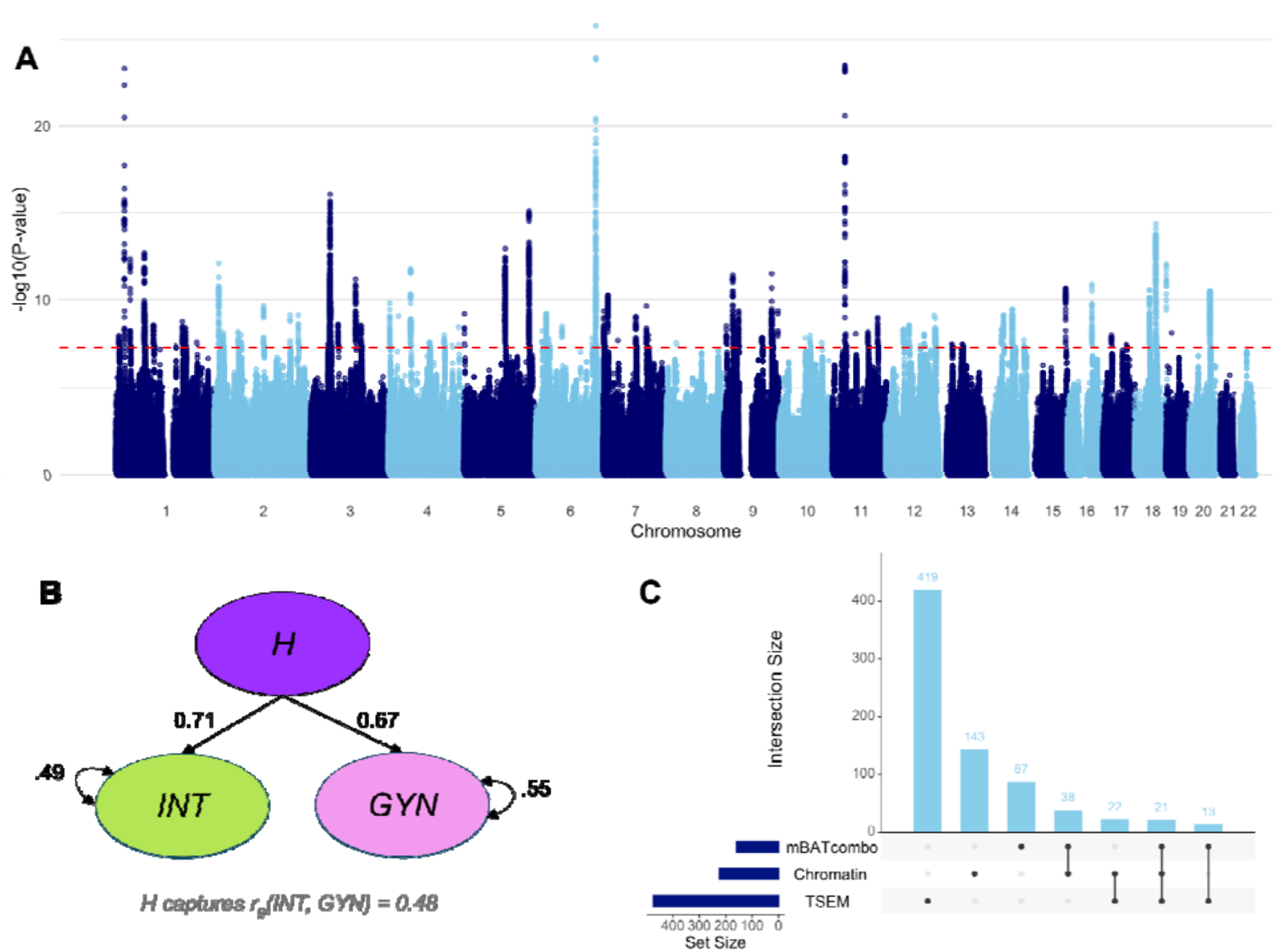
SNP and gene associations with shared internalising-gynaecological liability. **A)** Autosomal SNP associations (y-axis = -*log_10_p*) with the hierarchical latent factor (*H*) which captures the 0.48 correlation between internalising and gynaecological liability. The genome-wide significance threshold of *p* = 5x10^-8^ is indicated by the red dashed line. **B)** Simplified hierarchical latent factor model (excluding indicators which are given in Figure 1A). the hierarchical factor (*H*) loads onto the internalising and gynaecological latent factors, capturing their genetic correlation (r_g_=0.48). Standardised estimates shown. **C)** Overlap and convergence of gene mapping strategies: UpSet plot depicting the total set sizes and intersection counts of candidate protein-coding genes identified across three complementary functional mapping strategies. Horizontal green bars (bottom left): Total number of genes nominated by each individual approach: Transcriptome-wide SEM (TSEM; *n* = 475, excluding *P_Qgene_* < 0.05), 3D chromatin interaction mapping (*n* = 224), and mBAT-combo (*n* = 159). Vertical blue bars (top): Distribution of unique and shared gene intersections, with connected black dots below indicating the method combinations.

To characterise these heterogeneous loci, we examined indicator-level *z*-scores across all 11 traits and compared factor-level effects on *INT* and *GYN* using a Wald test in a free two-factor model (**Supplementary Table 7**). At the indicator level, the dominant signal was endometriosis for eight loci and uterine fibroids for two. At the factor level, seven loci were predominantly gynaecological (larger nominal effect on *GYN* than *INT*), two showed opposing effect directions (protective for internalising, risk-increasing for gynaecological), and one showed nominally significant effects on both factors which may be due to having a mix of heterogeneous and non-heterogeneous SNPs.

To assess novelty, we tested whether any of the independent genome-wide significant SNPs within each of the 91 loci was in LD (r² < 0.1, within 250 kb) with a genome-wide significant variant from the contributing univariate GWAS (sex-combined and female-specific). Seventy loci overlapped a previously reported variant and 21 were novel. Of these, 50 overlapped only internalising GWAS (most often MDD), 18 only gynaecological GWAS (mainly endometriosis and uterine fibroids), and two overlapped with both at 3p21.31 and 12q24.31 (**Supplementary Table 8**).

### Shared liability maps to brain-expressed genes clustered at a few pleiotropic loci

To map genome-wide significant SNPs to genes underlying the shared liability factor (*H*), we integrated positional, chromatin interaction and eQTL-based approaches (**Figure 2C**; **Table 2**). To ensure that mapping reflected shared rather than factor-specific signal, we removed SNPs with Q_SNP_ *p* < 5x10-8 and all SNPs within ±500kb of them before positional and chromatin analyses. Positional aggregation with mBAT-combo^29^ identified 159 significant protein-coding genes (*p*_Bon_ < 2.88x10^−6^; 0.05/17,359; **Supplementary Table 9**). FUMA (v2.2.0) mapped 224 genes through 3D chromatin interactions (Hi-C and promoter capture Hi-C; Supplementary Table 10), with looping predominantly in central nervous system tissues, including adult and fetal cortex, dorsolateral prefrontal cortex (DLPFC), and PsychENCODE promoter-capture data.

**Table 2.** Descriptive functional categorization of 94 genes nominated by at least two gene-mapping approaches in the analysis of shared internalising-gynaecological liability. Each gene was assigned one primary theme using functional descriptions attributed to NCBI Gene in GENECARDS^30^. Daggers (†) identify the 43 listed genes in the first dense chromosome 3 neighbourhood (GRCh38 chr3:48,989,889–50,504,244); double daggers (‡) identify the eight in the second (chr3:52,455,118–52,831,069). Neighbourhoods were defined by successive gene-interval gaps of no more than 100 kb and are proximity groups, not LD blocks.

| **Dominant mechanistic theme** | ***n* genes** | **Gene symbols** |
|---|---|---|
| **Neuronal signalling and synapses** | 13 | *AMIGO3<sup>†</sup>, BSN<sup>†</sup>, CACNA2D2<sup>†</sup>, CAMKV<sup>†</sup>, DRD2, GLS, GNA12, GRIK3, NCKIPSD, NT5DC2<sup>‡</sup>, SEMA3F<sup>†</sup>, TMEM106B, ULK2* |
| **Reproductive endocrine and urogenital development** | 1 | *CCDC62* |
| **Immune, inflammatory and extracellular matrix** | 8 | *DAG1<sup>†</sup>, ELN, HYAL2<sup>†</sup>, HYAL3<sup>†</sup>, ITIH4<sup>‡</sup>, MST1<sup>†</sup>, MST1R<sup>†</sup>, TUSC2<sup>†</sup>* |
| **Cell signalling, cytoskeleton and trafficking** | 15 | *AKAP10, ANKK1, ATP6V0A2, CYB561D2<sup>†</sup>, GNAI2<sup>†</sup>, INKA1<sup>†</sup>, MON1A<sup>†</sup>, NISCH<sup>‡</sup>, NPRL2<sup>†</sup>, RHOA<sup>†</sup>, RILPL1, RNF123<sup>†</sup>, SNRK, TMEM115<sup>†</sup>, WprDR6<sup>†</sup>* |
| **Chromatin, transcription, growth and RNA** | 24 | *DDIT3, DDX55, GLI1, GNL3<sup>‡</sup>, GTF2H3, IFRD2<sup>†</sup>, MBD6, MRM2, MSANTD1, NEK4<sup>‡</sup>, NOP14, NUDT1, P4HTM<sup>†</sup>, PBRM1<sup>‡</sup>, QRICH1<sup>†</sup>, RASSF1<sup>†</sup>, RBM5<sup>†</sup>, RBM6<sup>†</sup>, RERE, RGS12, SLC39A9, SNIP1, SPECC1, ZNF502* |
| **Metabolism, organelles and protein/RNA maintenance** | 18 | *ADAT2, AMT<sup>†</sup>, ANO10, APEH<sup>†</sup>, CISD2, DALRD3<sup>†</sup>, EIF2B1, ETFDH, GLT8D1<sup>‡</sup>, GMPPB<sup>†</sup>, GPX1<sup>†</sup>, KDM2B, MTRFR, NAA80<sup>†</sup>, NDUFAF3<sup>†</sup>, SPCS1<sup>‡</sup>, UBA7<sup>†</sup>, USP4<sup>†</sup>* |
| **Gonadal and germ-cell biology** | 3 | *C3orf62<sup>†</sup>, IHO1<sup>†</sup>, TTC12* |
| **General cellular or uncertain** | 12 | *CCDC71<sup>†</sup>, ENSG00000272104<sup>†</sup>, EXD2, FAM120AOS, KIAA1143, KLHDC8B<sup>†</sup>, NICN1<sup>†</sup>, TCTA<sup>†</sup>, TCTN2, TMED2, TRAIP<sup>†</sup>, ZC2HC1C* |

To identify tissues where *H*-associated genes are expressed, we first tested tissue specificity with MAGMA gene-property models across 30 general and 54 specific GTEx v8 tissue types. Associations were enriched in brain, pituitary, and cervix (general) and in cerebellar hemisphere, cerebellum, frontal cortex and cortex (specific; *p_Bon_* < 0.05; **Supplementary Table 11**). We therefore performed transcriptome-wide SEM (TSEM) in the 13 GTEx brain regions and pituitary. Cervix lacks expression prediction models due to small GTEx sample sizes, so we instead included the available female reproductive tissues (ovary, uterus and vagina), which are relevant to the gynaecological component of *H*.

Across these 17 tissues, TSEM identified 601 unique protein-coding genes (1,525 gene–tissue associations) whose predicted expression was associated with *H* (*p_FDR_* < 0.05; **Supplementary Table 12**). Of these associations, 1,092 (71.6%; 475 genes) showed no significant heterogeneity (*p*_Qgene_ ≥ 0.05), consistent with effects acting through *H*, whereas 433 (28.4%) were heterogeneous, suggesting factor or trait-specific regulation (**Supplementary Table 13**). Because the number of genes tested varied widely (1,317 in vagina to 5,025 in cerebellum), we compared the proportion of tested genes that were *H*-consistent rather than raw counts. This proportion was similar across tissue categories: 2.3% in brain, 2.5% in pituitary and 2.8% in reproductive tissues, with overlapping confidence intervals (**Extended Data Figure 3; Supplementary Table 14**). Among the 2,460 genes testable in both brain and reproductive tissues, 122 were *H*-consistent in brain and 83 in reproductive tissues, with 43 *H*-consistent in both. Of the 42 with a defined direction in each, 40 (95.2%) had the same direction of effect.

Gene-set analysis (MAGMA v1.08; 17,023 sets: 6,494 curated sets and 10,529 GO terms; MSigDB v2023.1.Hs) identified two significant sets, regulation of cell differentiation (GO biological process) and transcription regulator activity (GO molecular function) (*p_Bon_* < 2.94x10^-6^; **Supplementary Table 15**).

Convergence across methods defined 94 high-confidence genes supported by at least two of mBAT-combo, chromatin interaction mapping and TSEM (restricted to *p*_Qgene_ ≥ 0.05). Of these, 21 were supported by all three methods (**Figure 2C; Supplementary Table 16**). Because positional and chromatin mapping used Q_SNP_-filtered statistics and eQTL mapping was filtered on *Q_gene_*, all these genes arise from signal consistent with *H*.

High-confidence genes, supported by at least two methods, were strongly clustered. Fifty-one of 94 (54%) lay in two chromosome 3 neighbourhoods: 43 at chr3:48,989,889–50,504,244 (3p21.31) and eight at chr3:52,455,118–52,831,069 (3p21.1; GRCh38). *TTC12, ANKK1 and DRD2* formed a further cluster on chromosome 11. To summarise the functions of the high-confidence genes, we assigned each a primary theme using NCBI Gene summaries (**Table 2**). The largest groups were chromatin, transcription, growth and RNA processing (*n* = 24), metabolism and cellular maintenance (*n* = 18), cell signalling and trafficking (*n* = 15) and neuronal signalling and synapses (*n* = 13). The two chromosome 3 neighbourhoods contained 10 of 15 cell-signalling, 11 of 18 metabolism and 7 of 8 immune and extracellular-matrix genes. Six of the 13 neuronal genes lay in these neighbourhoods; the other seven were *DRD2*, *GLS*, *GNA12*, *GRIK3*, *NCKIPSD*, *TMEM106B*, and *ULK2*. These concentrations make the theme counts sensitive to regional gene density. Because the neighbourhoods were defined by gene proximity rather than LD or conditional association analysis, they may represent multiple independent signals.

*CCDC62* (a coactivator of nuclear oestrogen receptors at position 12q24.31) was the only gene assigned to reproductive endocrine and urogenital development, and three were assigned to gonadal or germ-cell biology (*C3orf62*, *IHO1*, *TTC12*), two of them in the chromosome 3 regions and one in the chromosome 11 cluster.

### Drug-target prioritisation implicates nervous-system therapeutic classes

To identify existing compounds targeting genes implicated in shared internalising–gynaecological liability, we queried DrugBank 6.0 (**Supplementary Table 17**). Of the 94 high-confidence target genes, 93 successfully mapped to at least one UniProt protein entry. Ten of these genes had at least one drug–target interaction, giving 116 unique drug-gene pairs involving 115 unique compounds. Most compounds targeted *DRD2* (94/115), followed by *CACNA2D2* (10/115), with the remaining eight genes having one to four compounds each. Compounds were concentrated in nervous system drug classes (OR = 5.48, *p* = 5.17x10^-21^, ATC class N), reflecting dopaminergic agents acting at *DRD2* (**Supplementary Table 18**).

### Chronic pain is a central bridge between internalising-gynaecological liability and related traits

We used Genomic Network Analysis (GNA^27^) to compare marginal and partial genetic correlations between the shared internalising–gynaecological factor (*H*) and the 11 significant candidate mediators. Marginal genetic correlations with *H* ranged from *r_g_*= -0.13 (sleep duration) to *r_g_*= 0.65 (chronic pain) (**Figure 3A**). After conditioning on all mediators and pruning network edges, only chronic pain (*p_rg_* = 0.39, SE = 0.04, p = 1.13x10^-20^) and IBS (*p_rg_* = 0.34, SE = 0.04, p = 4.31x10^-15^) retained direct edges with *H* (**Figure 3A; Supplementary Table 19**), consistent with mediation findings. The sparse network (Bonferroni-pruned, α = 0.05; CFI = 0.91, SRMR = 0.085) retained 10 of 66 possible edges (**Figure 3B**). Irritable bowel disease (IBD) and hypothyroidism (THY) lost all partial correlations after conditioning. Chronic pain acted as a bridge between *H* and the remaining seven traits. Insomnia, migraine and BMI connected to *H* only through chronic pain; sleep duration connected via insomnia; metabolic syndrome and CRP via BMI; and type 2 diabetes via metabolic syndrome.

**Figure 3.**
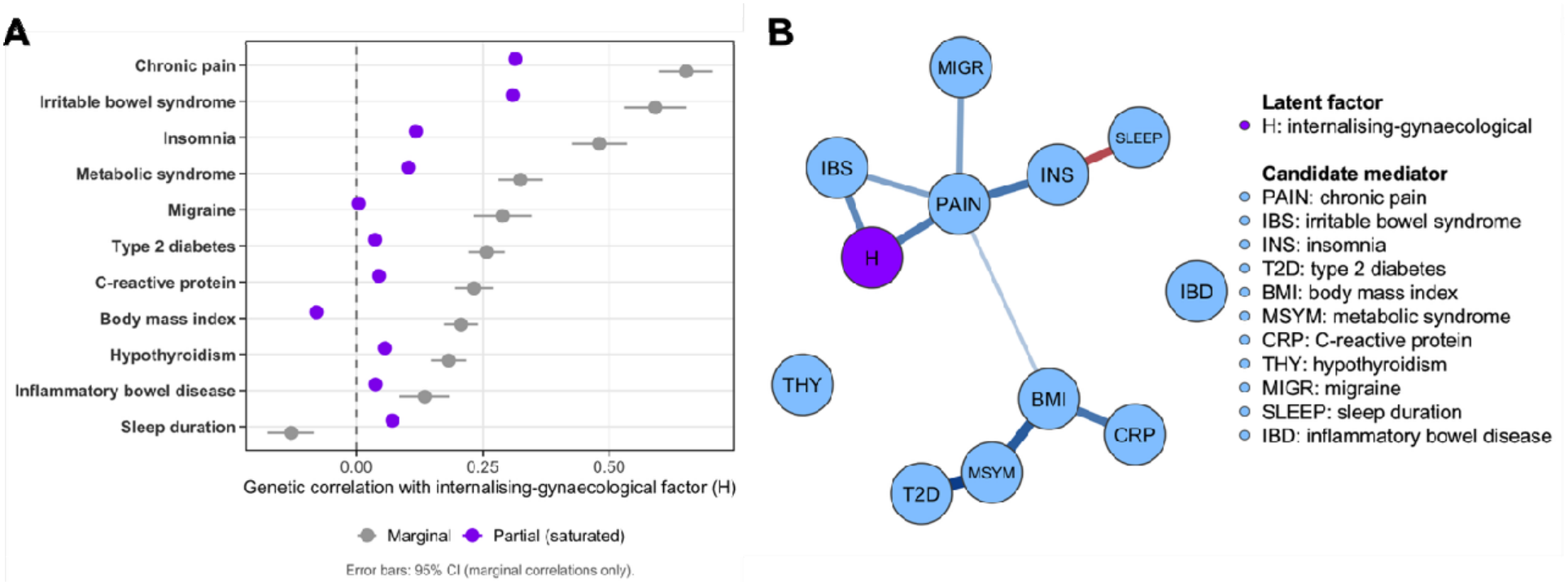
Chronic pain and irritable bowel syndrome carry the genetic association between the internalising-gynaecological factor and candidate mediators. **A**, Marginal (grey) and partial saturated (purple) genetic correlations between the internalising-gynaecological factor (*H*) and each candidate mediator. Points show estimates and horizontal bars show 95% confidence intervals. **B**, Sparse genetic network of *H* (purple) and the candidate mediators (blue), estimated by maximum likelihood with recursive Bonferroni pruning and re-estimation. Edges show partial sparse genetic correlations. Blue edges are positive, red edges are negative, and edge width and saturation scale with the magnitude of the correlation. Unconnected nodes have no partial genetic correlation that survived pruning.

Borderline model fit likely reflects insufficient power in two traits for a network of this size^27^ (IBD: h^2^_z_ = 11.6; CRP: h^2^_z_ = 12.5; THY: h^2^_z_ = 13.5); no mediator pair exceeded *r_g_* = 0.72, ruling out multicollinearity (**Supplementary Table 3B**). A sensitivity analysis excluding IBD, CRP and THY yielded substantially improved fit (n = 9; CFI = 0.94, SRMR = 0.07) with the direct edges of chronic pain and IBS with *H* unchanged (**Extended Data Figure 4**; **Supplementary Table 20**).

## Discussion

Here, we mapped the female-specific genetic liability shared across common internalising and gynaecological conditions to clarify its underlying biology. We observed moderate cross-domain overlap that was largely, though not entirely, mediated by chronic pain and irritable bowel syndrome. Multivariate GWAS of this shared liability identified pleiotropic loci enriched in brain and pituitary expression, highlighting therapeutic targets and drug repurposing candidates.

Genetic studies have consistently identified a well-defined internalising factor capturing shared liability across depression, anxiety, and PTSD, in both sex-combined and female-specific analyses^31,32^. Our model replicated this structure and found it correlated moderately with a gynaecological factor (*r_g_* = 0.48), aligning with previous depression–gynaecological estimates^9^. The strongest cross-domain correlation, between pelvic inflammatory disease (PID) and PTSD, may reflect shared stress and immune pathways, consistent with PTSD’s known genetic links to autoimmunity and inflammation^33,34^, its observational association with PID^35^, and trauma-induced systemic inflammation^36^.

PCOS was recently reclassified as polyendocrine metabolic ovarian syndrome (PMOS) to better reflect its multisystemic endocrine and metabolic pathophysiology^20,28^. Consistent with this distinct profile, PMOS loaded and correlated weakly with other gynaecological conditions in our model, replicating previous findings^9^. Further, conditions with prominent menstrual and pelvic-pain features (dysmenorrhea, menorrhagia, PID, and ovarian cysts) loaded near unity, suggesting the gynaecological factor primarily captures this pain-related phenotypic cluster. The weak mediation by metabolic traits that we observed further supports this. The well-documented link between PMOS and depression^8^may therefore arise through metabolic pathways or causal effects of depression liability^37^, rather than shared gynaecological risk.

Chronic pain and internalising conditions frequently co-occur – affecting up to 65% of patients with depression^38^– with this relationship particularly pronounced in females^39^. Twin-based evidence indicates that shared genetic factors largely account for this co-occurrence^40,41^, consistent with chronic pain emerging as the strongest genetic mediator of internalising–gynaecological liability in our analysis. In females, chronic pelvic pain specifically is sustained through macrophage and mast cell activation, neuroinflammation, and peripheral and central sensitisation^14^ processes that may amplify somatosensory signalling across multiple systems. In our genomic network analysis, chronic pain was the most connected mediator, acting as a bridge between the shared internalising–gynaecological liability (*H*) and the wider comorbidity network. Notably, elevated C-reactive protein liability showed no direct connection to *H*, instead connecting via chronic pain and BMI, suggesting that inflammatory signals shared with *H* may act through both pain and metabolic pathways.

IBS, a disorder of gut–brain interaction characterised by visceral hypersensitivity and altered motility^42^, was the second strongest mediator of shared internalising–gynaecological liability. IBS has phenotypic and genetic links with internalising conditions^43,44^, and responds to antidepressant treatment^45^. Further, gastrointestinal and gynaecological conditions share genetic loci implicating oestrogen regulation and inflammation^46^, while shared loci with depression implicate gastric-mucosal pathways^22^. In our genomic network analysis, IBS retained a direct association with *H* independent of chronic pain and all other mediators, suggesting a gut–brain pathway that is distinct from pain sensitisation. Mechanistically, this gut–brain connection may involve the estrobolome – gut microbiota whose enzymatic activity regulates circulating bioactive oestrogens^17,47^. Given oestrogen’s role in both visceral pain processing and mood neurocircuitry^11^, gut–brain and endocrine pathways offer a plausible biological bridge between gynaecological and internalising liability.

Gene mapping of shared gynaecological–internalising loci prioritised 94 genes, with the architecture converging predominantly on neurotransmitter systems. The largest signals were concentrated in two gene-dense chromosome 3 regions (3p21.31, 3p21.1) and the chromosome 11 *TTC12*–*ANKK1*–*DRD2* cluster, which are broadly implicated in psychiatric and substance-use disorders, respectively^48–51^. Established psychiatric candidates include *GRIK3,* which encodes a glutamate kainate-receptor subunit^52,53^, and *DRD2* which encodes a dopamine receptor and is the primary target of antipsychotics^54^, both further supporting a shared neurobiological substrate. Beyond this psychiatric signal, several mapped genes align with the mediating pathways identified in our network analysis. *CACNA2D2* encodes a gabapentinoid target for neuropathic pain^55^; *SEMA3F* lies at a locus shared by endometriosis, gastrointestinal disorders, and early menarche ^46^; and *DRD2* antagonists act as gastric prokinetics^56^, together converging on the pain and gut–brain pathways implicated by chronic pain and IBS mediation.

Drug repurposing analysis extended these findings by highlighting *DRD2* and *CACNA2D2* as the top candidates with existing pharmacology. *DRD2,* the primary target of antipsychotics whose reduced availability is linked to anhedonia and depression^57^, is also targeted by dopamine agonists used to treat hyperprolactinaemia. Because dopamine inhibits pituitary prolactin secretion, and dysregulated prolactin disrupts reproductive function^58^, *DRD2* may represent a molecular substrate through which dysregulated dopamine signalling confers shared risk across psychiatric and gynaecological domains. *CACNA2D2,* the target of gabapentinoids widely used for neuropathic pain, aligns with chronic pain as our strongest mediating pathway. However, gabapentin failed to reduce chronic pelvic pain in a large clinical trial^59^. More broadly, therapeutic translation is limited because genetic effect directions remain unknown (both *DRD2* agonists and prolactin-raising antipsychotic antagonists appear), eQTL-based directions have high false-sign rates^60^, and both genes lie in clusters where the causal gene is undetermined. The predominance of *DRD2* in repurposing results may also reflect the depth of dopaminergic pharmacology in existing drug databases rather than a uniquely strong signal, potentially obscuring equally relevant but less-studied targets. These findings are therefore hypothesis-generating, pointing to dopaminergic and calcium-channel pathways as candidates for follow-up.

The genetic architecture of shared internalising–gynaecological liability was predominantly neural rather than reproductive-endocrine. Despite the gynaecological nature of the phenotypes, classical sex-hormone signalling was rare among prioritised genes. *CCDC62*, an oestrogen-receptor coactivator, was the only clear example, while IHO1, which initiates meiotic double-strand breaks, points to fundamental reproductive cell biology rather than endocrine dysregulation. This mirrors our network findings, where pain and gut–brain pathways emerged as the dominant mediators, suggesting that what gynaecological and internalising conditions share genetically is rooted in neurobiology rather than hormonal signalling. Tissue enrichment reinforced this interpretation, where MAGMA enrichment was strongest in brain and pituitary, and TSEM found *H*-consistent associations at comparable rates and concordant directions across brain, pituitary, and reproductive tissues, indicating broadly shared regulation rather than tissue-specific effects. Whether reproductive tissue contributions are genuinely absent or simply undetectable remains open. GTEx predominantly samples post-reproductive donors (ages 50– 70), contains fewer testable genes in reproductive tissues (1,317–1,906 versus up to 5,025 elsewhere), and uses sex-combined samples for non-reproductive tissues^61^, all of which could obscure cell-type-specific effects in endometrial epithelium or life-stage-specific regulation during key reproductive transitions.

This study has several limitations. First, internalising GWAS were better powered than gynaecological GWAS. Although GenomicSEM weights genetic covariances by sampling precision, the shared factor captured more internalising than gynaecological genetic variance (51% vs. 45%), and heterogeneity in underpowered traits may be missed (eight of the ten heterogeneous loci were driven by endometriosis, the best-powered gynaecological trait). Second, reliance on health records and self-report for some phenotypes means healthcare-seeking and ascertainment biases could inflate cross-domain correlations; conversely, diagnostic delay in gynaecological conditions due to bias or symptom overlap with internalising conditions^62^ may reduce case capture and lead to conservative estimates of shared liability. Third, mediation and network analyses partition genetic covariance without establishing causality, as reversed models fit identically. Sample overlap across biobanks currently restricts Mendelian randomisation, which will be possible as sex-stratified samples grow. These linear, additive models may also obscure severity-dependent relationships, such as between BMI and endometriosis^63^, understating metabolic roles. Fourth, using European-ancestry cohorts may miss ancestry-specific liabilities, such as elevated uterine fibroid prevalence in women of African ancestry^64^. Finally, our female-only design cannot test sex differences, and X-chromosome data was only available in the internalising GWASs.

In summation, internalising and gynaecological disorders share a partly common genetic basis in females, largely accounted for statistically by pain and gut-brain traits. Shared loci cluster within pleiotropic regions dominated by neural rather than reproductive-endocrine signal. These findings generate mechanistic and drug-repurposing hypotheses that require fine-mapping, causal inference and diverse, sex-stratified datasets to validate.

## Online Methods

### GWAS summary data and trait selection

We obtained publicly available genome-wide association meta-analysis summary statistics from recent, high-powered studies for female-specific psychiatric internalising and gynaecological phenotypes. Detailed information on phenotypes, sample counts, and associated statistics for each set of summary statistics is given in **Supplementary Table 1**.

### GenomicSEM

Genomic structural equation modelling (GenomicSEM, v0.0.5) is a multivariate method that combines SEM with genomic data to model hypothesis-driven shared genetic covariance across related polygenic traits^26^. To prepare summary statistics for GenomicSEM, we performed linkage disequilibrium score regression (LDSC) using the 1000 Genomes Phase 3 reference panel (restricted to HapMap3 SNPs [Broad Institute]) to estimate SNP-heritability and genetic covariances. Since GenomicSEM requires sufficiently powered summary statistics, we excluded traits whose summary statistics had h^2^_z_ < 4. This selection process resulted in 4 internalising (anxiety disorder, major depressive disorder, post-natal depression, post-traumatic stress disorder) and 9 gynaecological conditions (dysmenorrhea, endometriosis, infertility, menorrhagia, ovarian cysts, polycystic ovary syndrome, genital polyps, pelvic inflammatory disease, uterine fibroids). We then removed post-natal depression for high collinearity with major depressive disorder (removed the lower-powered traits) and removed polycystic ovary syndrome (PCOS) for a low factor loading below the 0.4 threshold (PCOS loading = 0.23) in an exploratory factor analysis, resulting in 11 traits specified in our final model (**Supplementary Table 1**).

We then built the following factor models and report factor loadings, variances and model fit indices (comparative factor index [CFI], standardised root mean square residual [SRMR]): 1) A correlated two-factor model, one factor for gynaecological conditions (*GYN*) and a second factor for internalising conditions (*INT*), with a correlation path specified between the latent factors (*GYN* ∼∼ *INT*); 2) A hierarchical factor model with two intermediate latent factors, (*GYN* and *INT*), which have loadings fixed at 1.0 onto a shared latent hierarchical factor (*H*) and are orthogonal to each other (*GYN* ∼∼ 0\**INT*). This model is statistically equivalent (same model fit) to the correlated factor model but enables the isolation of the shared covariance amongst *GYN* and *INT*.

### GenomicSEM mediation models

We used GenomicSEM to test whether candidate traits statistically account for the genetic covariance between the gynaecological (*GYN*) and internalising (*INT*) factors. Fourteen candidate mediators (**Supplementary Table 3**) were selected *a priori* from domains implicated in gynaecological–psychiatric comorbidity: chronic pain and central sensitisation^12–15^, immune-inflammatory activity^14,16^, gastrointestinal dysfunction^17,18^, sleep and fatigue^19^, and endocrine-metabolic regulation^20,21^.

For each of the 14 mediators, we fitted a model in which GYN predicted the mediator (a path), the mediator predicted INT (b path), and GYN predicted INT directly (c′). The indirect effect was a × b, the total effect c′ + a × b, and the proportion mediated (a × b)/(c′ + a × b). Standard errors for indirect effects were derived by the delta method^65^. Because genetic correlations are non-directional and both directions are biologically plausible, models for each mediator were also fitted in the reverse direction (INT → mediator → GYN). We then fitted a joint model including all mediators significant in the primary direction (*n* = 10), with mediator residual covariances freely estimated, to obtain the total and specific indirect effects. The same mediator set was used in both directions to allow direct comparison. Mediators were added sequentially in descending order of single-mediator effect (ranked within each direction) to estimate the cumulative proportion mediated, and each was omitted in turn (leave-one-out) to estimate its unique contribution.

Models were estimated by diagonally weighted least squares on the standardised genetic covariance matrix, with latent variables scaled by fixing their variances to 1 (unit variance identification) and residual variances constrained to ≥ 0.0001. The residual variances for dysmenorrhea and pelvic inflammatory disease were estimated at this bound in the joint models. Because the outcome latent’s scale depends on the predictors in each model, we compared proportions mediated, which are scale-invariant, across models and directions. Indirect effects were considered significant at Benjamini–Hochberg FDR q < 0.05 across the 14 mediators, applied within each direction separately.

### Multivariate GWAS of the shared latent factor *H*

To retrieve SNP associations with shared genetic architecture between psychiatric and gynaecological conditions (*H*∼SNP), we conducted a multivariate GWAS within GenomicSEM for the hierarchical latent factor and its corresponding model with minor allele frequency (MAF) > 0.01. We also conducted an unconstrained multivariate GWAS to compute SNP effects on each intermediate factor (*INT*∼SNP and *GYN*∼SNP) to calculate Q_SNP_ heterogeneity, which is a measure of whether SNP effects operate through shared architecture or are specific to one factor.

### Identification of novel loci

To assess locus novelty, we compared independent genome-wide significant SNPs from the shared liability GWAS against summary statistics from the 14 contributing univariate GWAS (sex-combined and female-specific) using PLINK v1.9. For each previous GWAS, index SNPs and their LD proxies (r² ≥ 0.1, within 250 kb) were extracted at genome-wide significance (p < 5×10⁻ ). A pseudo p-value file combining the current and previous GWAS SNPs was then clumped against the 240 independent significant SNPs from the 91 FUMA-defined loci, using a 50k random White British UK Biobank sample as the LD reference (r² threshold = 0.1, 250 kb window). A locus was classified as non-novel if any of its independent signals fell within the LD window of a previously reported variant; loci with no such overlap were classified as novel.

### Functional annotation: genes, pathways and tissues

We identified genes associated with the shared factor *H* through three complementary mapping strategies: (1) gene-based positional mapping with mBAT-combo, (2) chromatin interaction, and (3) TSEM. We defined ‘high-confidence’ genes as those implicated by at least two methods and each resultant gene was assigned one primary theme using functional descriptions attributed to NCBI Gene in GENECARDS^30^.

Gene-based association testing of SNPs associated with *H,* removing heterogeneous SNPs to retain those with strong evidence of a shared internalising–gynaecological pathway (Q_SNP_ *p* < 5x10^-8^) was conducted with mBAT-combo^29^ (implemented in GCTA v1.94.1), which combines mBAT and fastBAT via a Cauchy combination test to improve detection of multi-SNP gene–trait associations, particularly where LD-induced masking limits power. mBAT-combo aggregates association evidence from variants assigned to a gene region. SNPs were assigned to 54,145 ENSGID genes from GENCODE v40 (hg19). After restricting to protein-coding genes, Bonferroni correction set the significance threshold at *p_Bon_* < 2.88x10^−6^ (0.05/17,359).

Chromatin interaction mapping was run in FUMA SNP2GENE (v1.8.2; Ensembl v102) on the heterogeneity-filtered (Q_SNP_ *p* < 5x10^-8^) summary statistics of the shared factor *H* for 12 built-in datasets: Hi-C from adult and fetal cortex^66^; Hi-C from adrenal gland, dorsolateral prefrontal cortex, hippocampus, and ovary (GSE87112^67^); PsychENCODE enhancer–promoter links and promoter-anchored loops^68^; and FANTOM enhancer–promoter correlations by cell type and organ^69^. Interactions were retained at *FDR* < 1 × 10 . A gene was mapped when a SNP-containing region interacted with its promoter region (250 bp upstream to 500 bp downstream of the transcription start site), with SNPs restricted to enhancers and genes to promoters defined in 16 Roadmap Epigenomics epigenomes (Roadmap Epigenomics Consortium, 2015) from adrenal gland, brain (12), breast (2) and ovary (1). No CADD, RegulomeDB or chromatin-state filters were applied.

We tested tissue specificity using MAGMA gene-property analysis across 30 general and 54 specific GTEx v8 tissue types^70^ (Bonferroni-corrected across tissues). Given enrichment in brain, pituitary, and cervix, we then applied transcriptome-wide structural equation modelling (TSEM; GenomicSEM v0.0.5) to the 13 GTEx brain regions, pituitary, and – because small sample sizes limited prediction models in cervical tissue – available female reproductive tissues (ovary, uterus, and vagina). Restricting TSEM to these tissues also limited the multiple-testing burden. TSEM extends transcriptome-wide association (TWAS) to a multivariate framework, testing whether genetically predicted expression is associated with the latent factor (shared gynaecological–internalising liability)^71^. Univariate TWAS estimates for each indicator were generated in FUSION using GTEx v8 cis-eQTL weights and combined with multivariable LDSC, giving 10,379 genes tested (45,622 gene-tissue pairs). For each gene, *Q_gene_* tested for heterogeneity by comparing a model in which expression acts through *H* with one in which it affects each indicator independently. We retained only genes with a non-significant *Q_gene_*, which indicates effects consistent with *H*. Associations were *FDR*-corrected across all gene-tissue sets.

We used MAGMA v1.08 gene-level p-values were computed by mapping SNPs to protein-coding genes within a 35kb upstream and 10kb downstream window, using the 1000 Genomes Phase 3 European reference panel. These were used as input for gene-set enrichment analysis against 17,023 curated gene sets and Gene Ontology (GO) terms from the Molecular Signatures Database MsigDB v2023.1Hs^72^ to identify significant gene sets.

### Identification of drug targets using DrugBank data

We identified drugs associated with the high-confidence genes for *H* using DrugBank 6.0^73^. Proteins encoded by the high-confidence genes were mapped to UniProt entries via Ensembl annotation (*biomaRt* R package v2.64.0; Ensembl release 116) and cross-referenced against the DrugBank bonds and bio-entity tables (https://docs.drugbank.com/csv/), which captures pairwise binding relationships across four categories: (1) targets of medicine action; (2) enzymes inhibited, induced, or involved in medicine metabolism; and (3–4) carrier or transporter proteins involved in membrane transport. Associated drugs were annotated with Anatomical Therapeutic Chemical (ATC) codes from the DrugBank ‘drugs’ and ’category_mappings’ tables. Finally, we performed an over-representation analysis using Fisher’s exact test (p < 0.05) to evaluate whether the 115 identified drugs were significantly enriched within specific ATC classes relative to all ATC-annotated drugs in DrugBank.

### Marginal versus partial genetic correlations with Genomic Network Analysis (GNA)

We used genomic network analysis^27^ (GNA v0.0.1) to estimate marginal and partial (conditional) genetic associations among the 11 *FDR*-significant mediators and the *H* factor. A genomic network was estimated by maximum likelihood (traitNET) from the LDSC genetic covariance matrix and its sampling covariance, giving partial genetic correlations. We then derived a sparse network by iteratively removing edges not significant at a Bonferroni-corrected threshold (0.05/55 tested edges) before re-estimating the remaining parameters. Latent factors entered the network as nodes via the model-implied covariance with the mediators. Edges are undirected, so, unlike the mediation models, the network imposes no directionality and shows which associations persist after conditioning on all other nodes.

## Data Availability

All data produced in the present study are available upon reasonable request to the authors upon publication

## Author contributions

P.Z.G conceived the study, conducted all analyses and wrote the manuscript. J.G.T supervised the work, provided support for statistical analyses, study design and interpretation. B.L.M, J.T.T and E.M.D assisted with study design and interpretation. All authors critically reviewed the manuscript for important intellectual content

## Funding and acknowledgements

This work was supported by NHMRC Investigator Grant 2027002 awarded to J.G.T. We thank Isabelle M. McGrath for feedback on an earlier draft and Pierre Youssef for developing the code to identify novel loci.

