## Supplementary Figures for "Shared genetic liability links internalising and gynaecological conditions in females"

**Extended Data Figures 1-4**

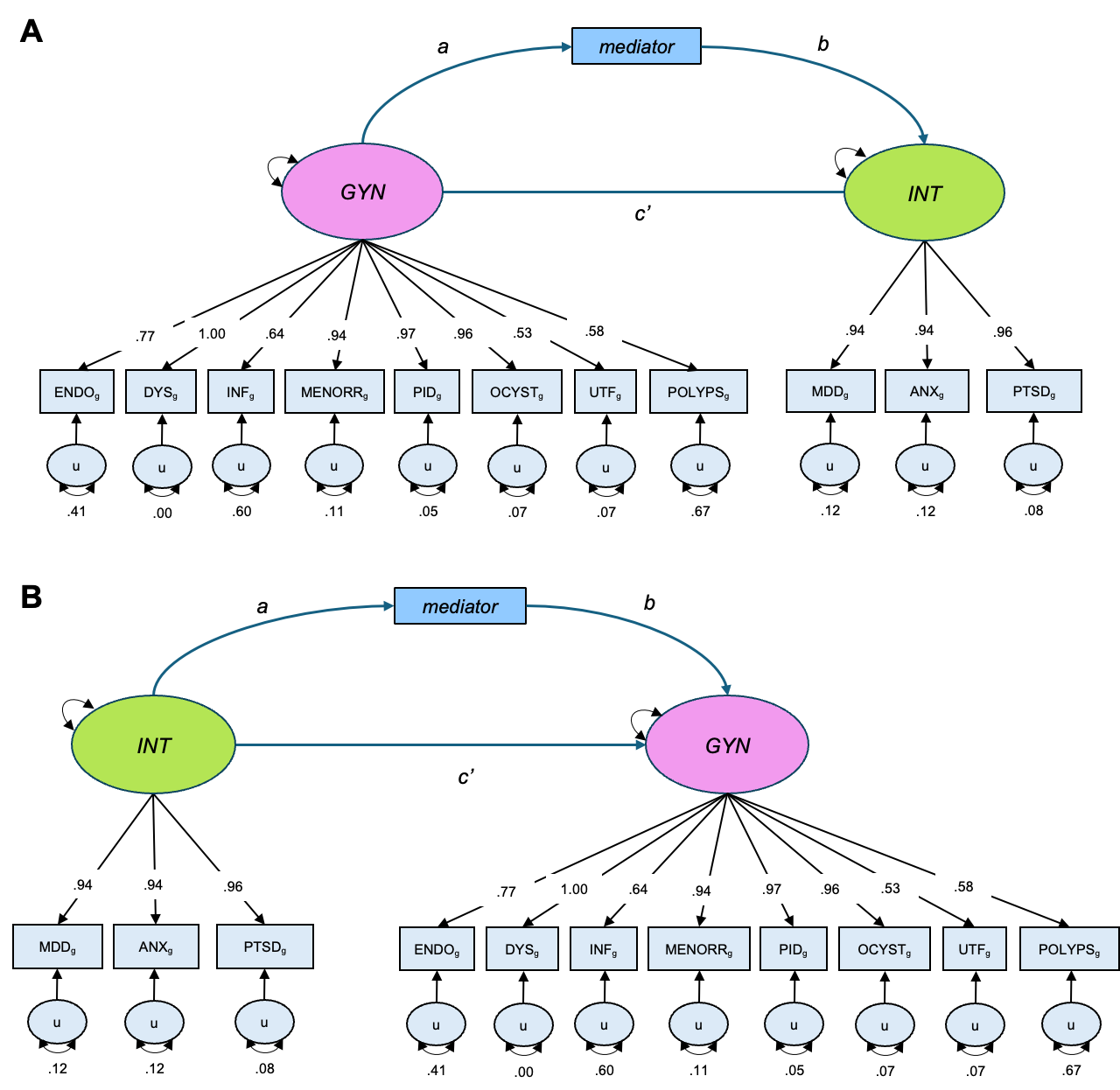

**Extended Data Figure 1. Statistical mediation and genomic network architecture of internalising and gynaecological genetic liability.** GenomicSEM path diagrams for statistical mediation of gynaecological (GYN) and internalising (INT) latent genetic factors (ovals), with assumed directionality GYN → INT (**A**) and INT → GYN (**B**). Rectangles represent univariate traits; single-headed arrows represent factor loadings; curved double-headed arrows represent residual covariances. Regression pathways: path a (exposure → mediator), path b (mediator → outcome), direct effect c' (exposure → outcome controlling for mediator), and indirect effect a×b. While directionality is specified within the SEM syntax, these models evaluate statistical mediation of cross-sectional genetic covariance and cannot definitively establish temporal precedence or biological causality.

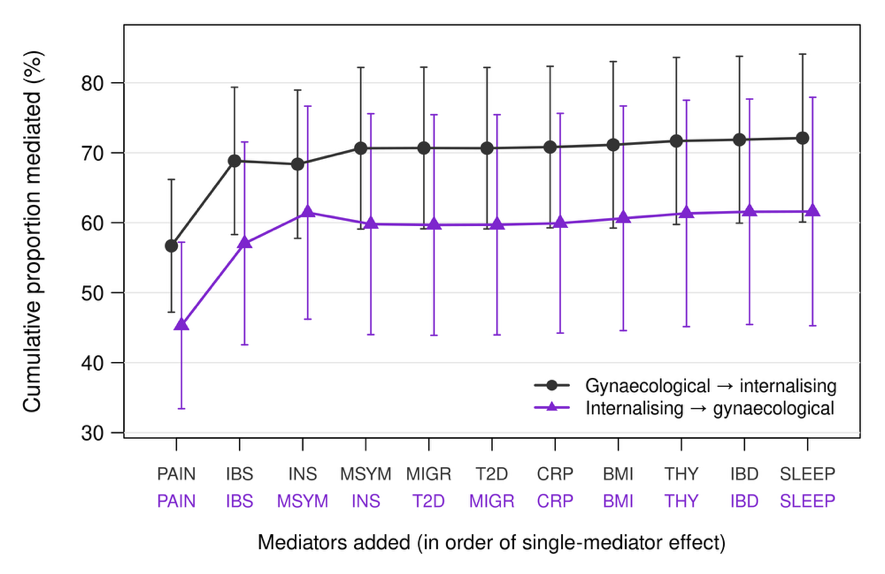

**Extended Data Figure 2. Incremental mediation between gynaecological and internalising liability.** Cumulative proportion of the genetic association between gynaecological and internalising factors mediated as candidate traits are added. Mediators were added to a parallel multiple-mediator GenomicSEM model one at a time, in descending order of single-mediator indirect effect within each direction (black, gynaecological → internalising; purple, internalising → gynaecological). Axis labels give the mediator added at each step for each direction. Points show the cumulative proportion mediated, and error bars show 95% confidence intervals (delta method). BMI, body mass index; CRP, C-reactive protein; IBD, inflammatory bowel disease; IBS, irritable bowel syndrome; INS, insomnia; MIGR, migraine; MSYM, metabolic syndrome; PAIN, chronic pain; SLEEP, sleep duration; T2D, type 2 diabetes; THY, hypothyroidism.

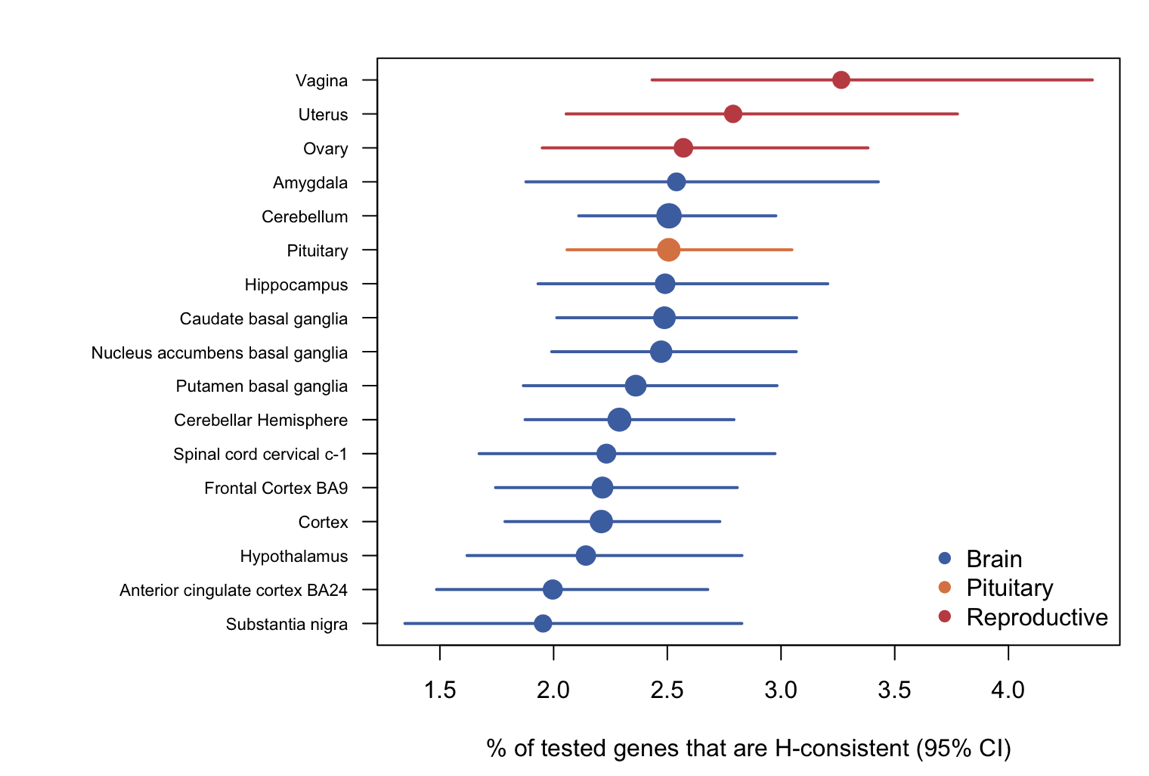

**Extended Data Figure 3. Proportion of tested genes consistent with the shared factor (*H*) across TSEM tissues.** A gene was *H*-consistent if its predicted expression was significantly associated with *H* at FDR < 0.05 and showed no significant heterogeneity across indicators (non-significant *Q*_Gene_). Points show percentages and horizontal bars show 95% confidence intervals. Point size is proportional to the number of genes tested in each tissue. Tissues are coloured by type (blue, brain; orange, pituitary; red, reproductive). Expression weights were derived from GTEx v8.

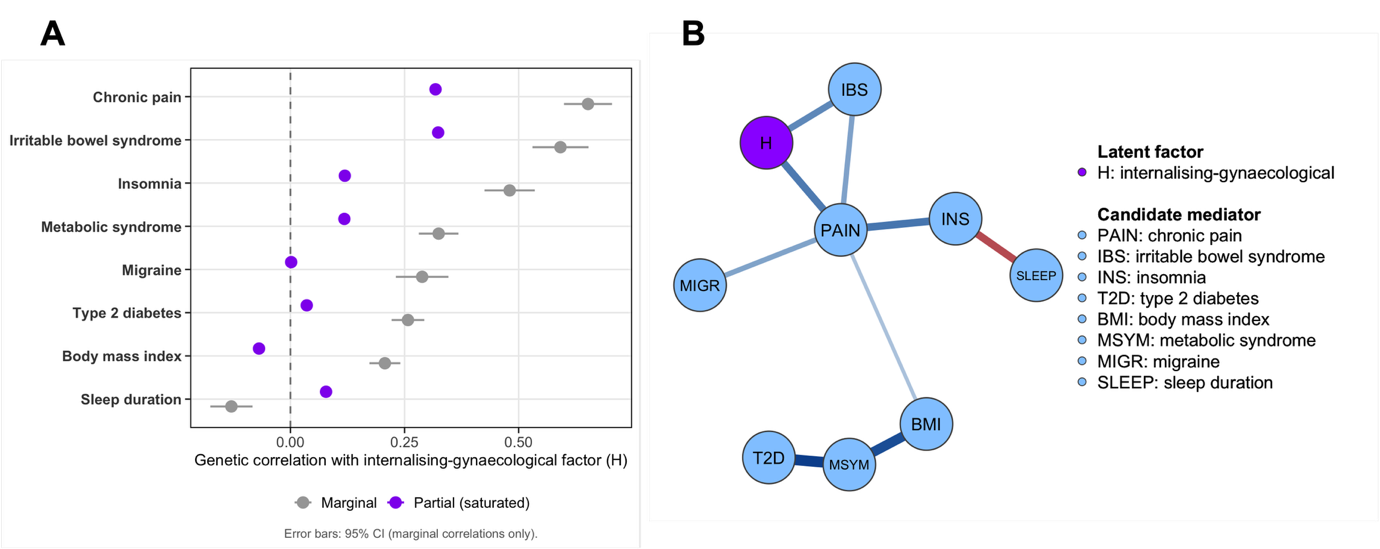

**Extended Data Figure 4. Sensitivity genomic network analysis excluding IBD (h^2^_z_ = 11.6) and CRP (h^2^_z_ = 12.5) shows improved model fit (CFI = 0.97; SRMR = 0.06) and chronic pain and IBS edges with H unchanged. A**, Marginal (estimated with LDSC; grey) and partial saturated (estimated with GNA; purple) genetic correlations between the internalising-gynaecological factor (*H*) and each candidate mediator. Points show estimates and horizontal bars show 95% confidence intervals. **B**, Sparse genetic network of *H* (purple) and the candidate mediators (blue), estimated by maximum likelihood with recursive Bonferroni pruning and re-estimation. Edges show partial sparse genetic correlations. Blue edges are positive, red edges are negative, and edge width and saturation scale with the magnitude of the correlation. Unconnected nodes have no partial genetic correlation that survived pruning.
